# VirtualIMR, a wire-free index of microvascular resistance from the resting coronary angiogram: diagnostic accuracy and exploratory cost-effectiveness in the CorMicA trial

**DOI:** 10.64898/2026.12.17.26370795

**Authors:** Robert A. Sykes, Robert Heggie, Dylan Tan, Colin Berry

**Affiliations:** School of Cardiovascular and Metabolic Health, University of Glasgow, Glasgow, United Kingdom; Health Economics and Health Technology Assessment, School of Health and Wellbeing, University of Glasgow, Glasgow, United Kingdom

## Abstract

**Aims:** Invasive coronary function testing guides stratified therapy in angina with no obstructive coronary arteries (ANOCA) but requires a pressure wire and adenosine. We assessed the diagnostic accuracy and cost-effectiveness of VirtualIMR, a wire-free index of microvascular resistance derived from the routine resting angiogram.

**Methods and results:** In the CorMicA trial, 151 randomised participants underwent invasive coronary function testing. VirtualIMR was derived from resting cine angiograms of the left anterior descending artery and the catheter aortic pressure, using a physiological model trained in independent cohorts. We used a decision-analytic model to compare the cost and quality-adjusted life years (QALYs) associated with three diagnostic strategies (no further test, the invasive interventional diagnostic procedure [IDP] and VirtualIMR) in patients without isolated vasospastic angina. The reference standard was invasive IMR ≥25. VirtualIMR was obtained in 145 of 151 patients (96%; 72% women), of whom 48 (33%) had IMR ≥25. The area under the receiver operating characteristic curve was 0.81 (95% CI 0.74– 0.89). At VirtualIMR ≥25, sensitivity was 81% (39/48; 95% CI 67–91%), specificity 84% (81/97; 75–90%) and accuracy 83% (120/145; 76–89%). VirtualIMR correlated with IMR (rho 0.55), with a mean difference of 0.8 units. In the model, VirtualIMR was less costly and more effective than no test (−£265 and 0.072 QALYs per patient), and less costly and less effective than the IDP (−£403 and −0.015 QALYs).

**Conclusion:** In patients with ANOCA, VirtualIMR identified abnormal microvascular resistance from the routine angiogram with good accuracy and, in an exploratory model, was likely to be cost-effective compared with no test. Prospective multicentre validation is warranted.

## Introduction

Angina with no obstructive coronary arteries (ANOCA) is common, accounting for almost half of patients with angina undergoing invasive coronary angiography in the CorMicA trial [1]. Coronary microvascular dysfunction and coronary vasospasm account for most cases and are associated with persistent angina, impaired quality of life and adverse outcomes [2–4]. In CorMicA, invasive coronary function testing with linked medical therapy improved angina and quality of life [1,5], at £4,500 per quality-adjusted life year (QALY) gained [6], and the 2024 European Society of Cardiology guidelines recommend invasive testing in patients with suspected ANOCA and persistent symptoms [7]. However, barriers to invasive testing include availability of a dedicated guidewire, a hyperaemic agent, additional procedure time and trained staff, and at present most patients with ANOCA do not undergo it despite guideline recommendation [8].

The index of microcirculatory resistance (IMR) quantifies microvascular resistance largely independently of the epicardial artery [9]. Angiography-derived estimates of IMR have been developed as an alternative to guidewire coronary instrumentation, with pooled sensitivity and specificity above 80% in early studies [10,11]. However, a blinded core laboratory comparison of five such methods found areas under the curve of 0.53 to 0.58 against wire-based IMR [12,13].

We have developed a novel angiographic method (VirtualIMR) integrating deep learning and angiographic flow metrics. This method estimates IMR from resting cine angiogram images and the mean aortic pressure recorded through the guiding catheter, without an additional pressure wire or hyperaemic agent. We aimed to determine, first, the diagnostic accuracy of VirtualIMR against invasive IMR in all randomised CorMicA participants and, second, to estimate the cost-effectiveness of VirtualIMR-guided stratified therapy in patients without isolated vasospastic angina from the perspective of the UK National Health Service.

## Methods

### Study population

This diagnostic accuracy study and economic evaluation used data from the Coronary Microvascular Angina (CorMicA) trial (ClinicalTrials.gov NCT03193294) and is reported according to the STARD 2015 checklist for reporting diagnostic accuracy and the CHEERS 2022 statement for Health Economic Evaluation Reporting [14,15]. Between 25 November 2016 and 12 November 2017, CorMicA randomised patients with angina and no obstructive coronary artery disease at invasive coronary angiography to disclosure of the result of an interventional diagnostic procedure (IDP) with linked medical therapy, or to standard care with the result withheld [1,5]. Each participant was assigned an endotype of microvascular angina, vasospastic angina, both, or non-cardiac chest pain according to Coronary Vasomotion Disorders International Study Group (COVADIS) criteria [16]. The trial was approved by the West of Scotland Research Ethics Committee 1 (ref. 16/WS/0192), and all participants gave written informed consent. Microvascular angina was defined by abnormal coronary flow reserve (CFR) or IMR, or by microvascular spasm during acetylcholine testing, and vasospastic angina by epicardial coronary artery spasm [1,16]. All randomised participants were included in the diagnostic accuracy study, whatever their endotype, and each was classified by their invasive IMR. VirtualIMR assesses microvascular resistance and does not detect spasm of either kind, so the target condition was abnormal microvascular resistance (IMR ≥25) rather than a CorMicA endotype. The economic evaluation was confined to participants without isolated vasospastic angina, for the reasons given under Health economic evaluation.

### Reference standard

The IDP has been described previously [1]. In brief, CFR, IMR and fractional flow reserve (FFR) were measured by bolus thermodilution with a pressure-temperature guidewire, usually in the left anterior descending artery (LAD), at rest and during intravenous adenosine (140 µg/kg/min), followed by acetylcholine testing. IMR was corrected for epicardial stenosis with the formula of Yong et al. [17], and IMR ≥25 defined abnormal microvascular resistance [1,16].

### Index test

VirtualIMR (University of Glasgow) estimates IMR from routine resting cine angiograms of the LAD, acquired during the same procedure, and the mean aortic pressure recorded through the guiding catheter. A deep-learning model trained on expert manual annotations segments the coronary lumen in each frame. The software objectively measures contrast transit along the LAD and applies a physiological model of the resting-to-hyperaemic response to return an estimate in IMR units. IMR is by definition a hyperaemic index. VirtualIMR does not induce or measure hyperaemia; it is an estimate of hyperaemic microvascular resistance predicted from resting measurements, and is expressed in IMR units so that the invasive threshold can be applied. The physiological model was trained on 552 paired invasive measurements from patients with angiographically unobstructed coronary arteries, identified from existing studies in our centre in which the invasive methods have been published [18,19]. All had given written informed consent to those studies and to pooled analysis of their data under existing ethical approvals. The training angiograms were acquired at 15 frames per second on GE Healthcare Innova systems at the Golden Jubilee National Hospital, Clydebank, UK, between 2018 and 2023. No CorMicA physiology was used in training. For this analysis, the trial angiograms and physiology records were accessed between 17 September and 24 November 2026. One author (DT), a member of the clinical research team, retrieved them using patient identifiers, and the angiograms were pseudonymised before analysis. VirtualIMR was derived by study number (RAS) from the pseudonymised angiograms and the aortic pressure alone, and the health economic analysis (RH) used the resulting outputs only. Analysts were unaware of the invasive results. The reference standard was measured during the trial, before VirtualIMR was developed, so it was obtained without knowledge of the index test. A VirtualIMR ≥25, matching the invasive threshold, was defined as abnormal before the analysis.

### Statistical analysis

The sample size was fixed by the trial, and no separate sample size calculation was made for this analysis. Continuous variables are presented as mean ± standard deviation or median (interquartile range) and were compared with the Mann-Whitney U test; categorical variables are presented as numbers (percentages) and were compared with chi-square or Fisher’s exact tests. Discrimination was assessed by the area under the receiver operating characteristic curve (AUC) with DeLong 95% confidence intervals (CI) [20]. Sensitivity, specificity, predictive values and accuracy at VirtualIMR ≥25 are reported with exact binomial CIs.

Agreement was assessed with Spearman’s correlation (bootstrap CI) and Bland-Altman analysis [21]. In an intention-to-diagnose analysis, patients without a result were counted as misclassified. Sensitivity analyses used uncorrected IMR as the reference, and were restricted to measurements in the LAD and to patients with FFR >0.80. Performance was also reported separately in participants with and without isolated vasospastic angina, and after exclusion of patients whose angiograms had contributed to the segmentation model. AUCs in women and men were compared with a z-test. In post hoc analyses, AUCs were compared in patients below and at or above the median height and body surface area (√[height in cm × weight in kg/3600]), the interaction of VirtualIMR with sex, height and body surface area was tested in logistic regression models of IMR ≥25 with likelihood ratio tests, and the AUC of wire-measured resting mean transit time was calculated overall and by sex. Analyses were performed in Python 3.12 and 3.13 (numpy, pandas and scipy), and a two-sided P <0.05 was considered statistically significant.

### Health economic evaluation

#### Model structure

We used a decision-analytic model to assess the costs and quality-adjusted life years associated with three hypothetical diagnostic pathways for patients with signs and symptoms of angina but no obstructive coronary arteries. The three diagnostic strategies considered were chosen to reflect the patient population included in the CorMicA clinical trial [1]. These include i) a strategy in which patients with ANOCA receive no further diagnostic testing following invasive coronary angiography, ii) a strategy in which patients with ANOCA receive the interventional diagnostic procedure delivered in the CorMicA trial, and iii) a strategy in which patients with ANOCA receive VirtualIMR (Fig 1). The model was confined to patients without isolated vasospastic angina. The IDP in the model was costed without acetylcholine testing, so neither the IDP nor VirtualIMR could diagnose vasospastic angina, and these patients would not benefit from either test. Assumptions regarding the costs and quality of life (expressed as quality-adjusted life years, QALYs) associated with test results were obtained from the CorMicA clinical trial economic evaluation [6] where possible and expert assumption where necessary (Table 1). We made the same assumptions for both the IDP and VirtualIMR strategies. A VirtualIMR ≥25 was treated as a diagnosis of MVA, equivalent to the diagnosis made by the IDP, and its sensitivity and specificity were taken from the comparison with invasive IMR ≥25 in participants without isolated vasospastic angina in this study. The difference in costs and QALYs in the model is driven only by the difference in diagnostic performance of each test and the cost of each test (these parameters are summarised in Table 2). The IDP is assumed to be the reference standard, so there are no false negatives or false positives associated with the IDP. It is assumed that patients with ANOCA who receive an incorrect diagnosis (e.g., false negatives) and those who receive no diagnosis (e.g., strategy i) are liable to re-present for a repeat coronary angiogram. The model was developed in Microsoft Excel (version 2611) and is available upon request.

**Fig 1.**
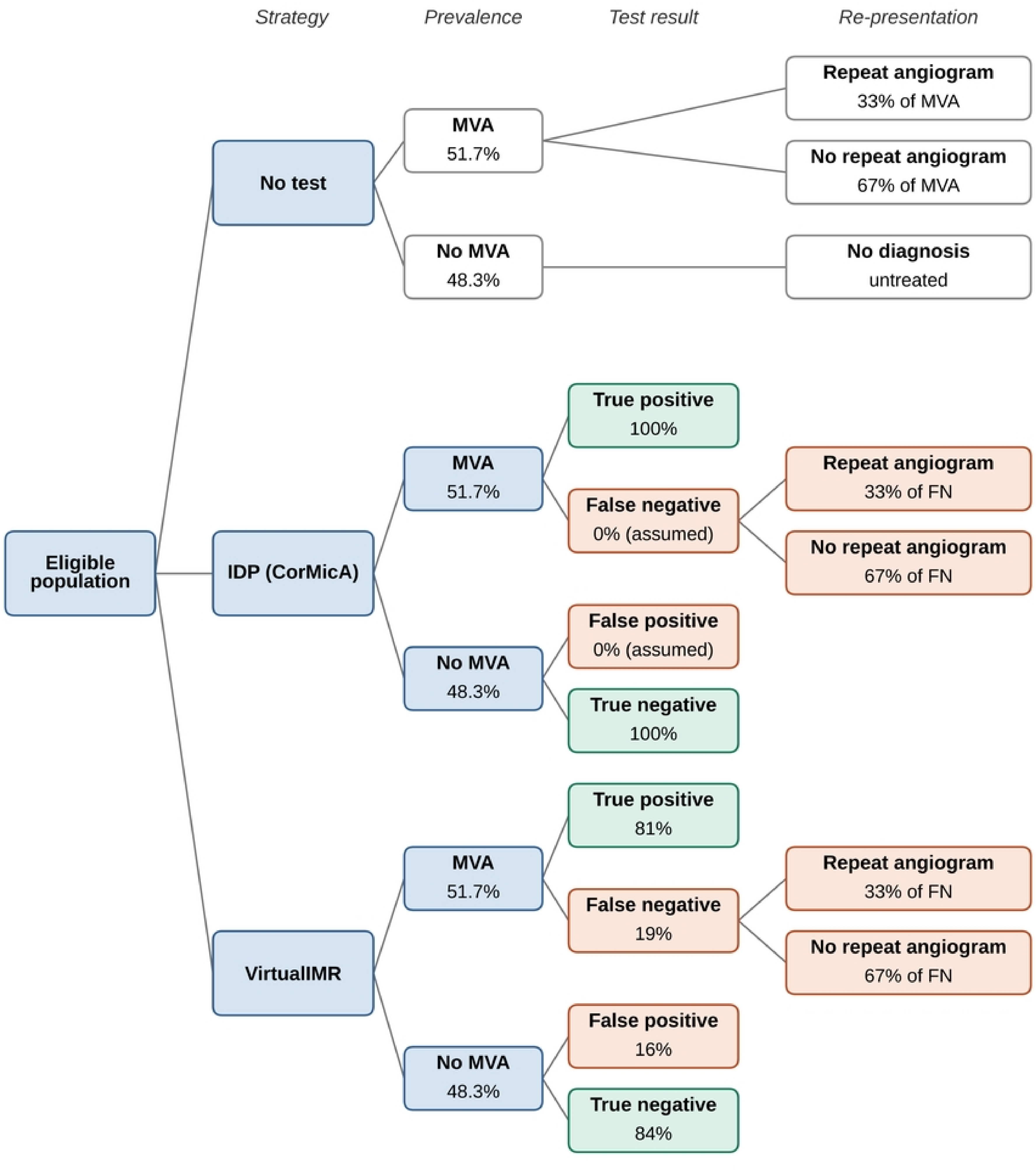
Structure of the decision-analytic model. The three diagnostic strategies, the prevalence of microvascular angina, the test results and re-presentation for repeat invasive coronary angiography. FN, false negative; IDP, interventional diagnostic procedure; MVA, microvascular angina.

**Table 1.**
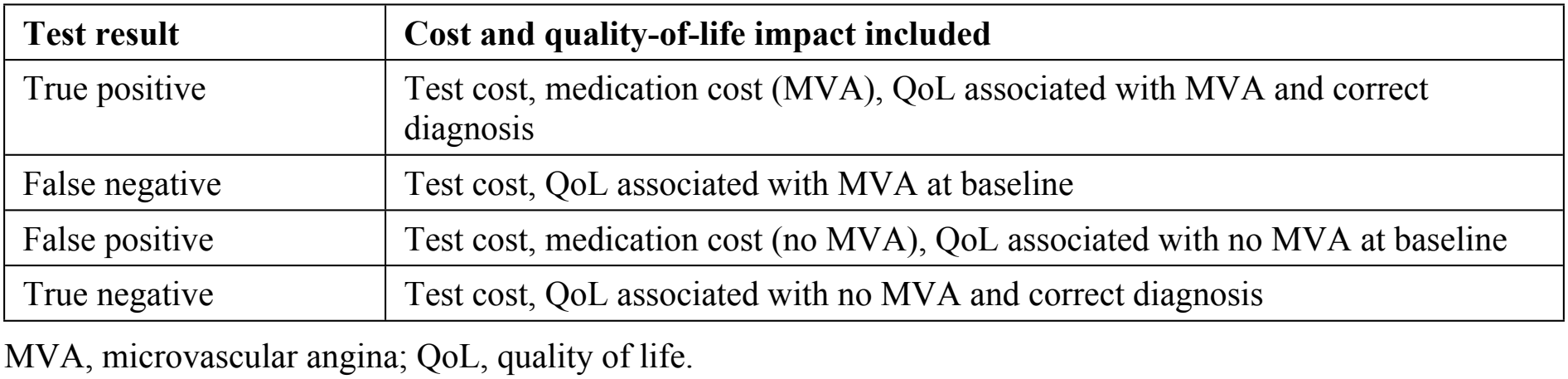
Assumptions regarding the impact of testing on costs and outcomes.

| **Test result** | **Cost and quality-of-life impact included** |
|---|---|
| True positive | Test cost, medication cost (MVA), QoL associated with MVA and correct diagnosis |
| False negative | Test cost, QoL associated with MVA at baseline |
| False positive | Test cost, medication cost (no MVA), QoL associated with no MVA at baseline |
| True negative | Test cost, QoL associated with no MVA and correct diagnosis |

MVA, microvascular angina; QoL, quality of life.

**Table 2.**
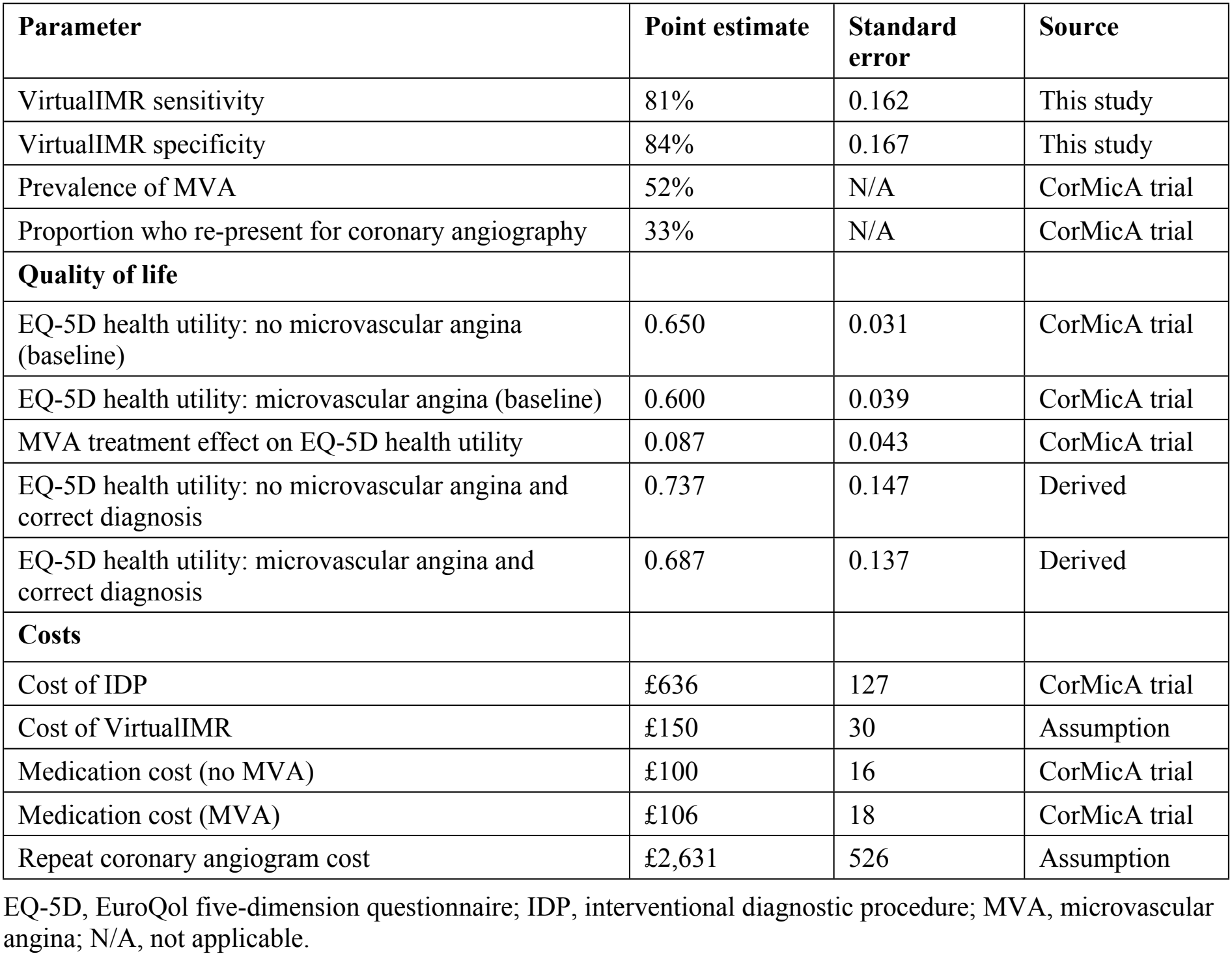
Model parameters.

| **Parameter** | **Point estimate** | **Standard error** | **Source** |
|---|---|---|---|
| VirtualIMR sensitivity | 81% | 0.162 | This study |
| VirtualIMR specificity | 84% | 0.167 | This study |
| Prevalence of MVA | 52% | N/A | CorMicA trial |
| Proportion who re-present for coronary angiography | 33% | N/A | CorMicA trial |
| **Quality of life** |  |  |  |
| EQ-5D health utility: no microvascular angina (baseline) | 0.650 | 0.031 | CorMicA trial |
| EQ-5D health utility: microvascular angina (baseline) | 0.600 | 0.039 | CorMicA trial |
| MVA treatment effect on EQ-5D health utility | 0.087 | 0.043 | CorMicA trial |
| EQ-5D health utility: no microvascular angina and correct diagnosis | 0.737 | 0.147 | Derived |
| EQ-5D health utility: microvascular angina and correct diagnosis | 0.687 | 0.137 | Derived |
| **Costs** |  |  |  |
| Cost of IDP | £636 | 127 | CorMicA trial |
| Cost of VirtualIMR | £150 | 30 | Assumption |
| Medication cost (no MVA) | £100 | 16 | CorMicA trial |
| Medication cost (MVA) | £106 | 18 | CorMicA trial |
| Repeat coronary angiogram cost | £2,631 | 526 | Assumption |

EQ-5D, EuroQol five-dimension questionnaire; IDP, interventional diagnostic procedure; MVA, microvascular angina; N/A, not applicable.

#### Perspective and discounting

The perspective used in this evaluation is that of the UK National Health Service (NHS) [22]. A time horizon of one year was chosen as it was assumed sufficient to compare the costs and QALYs associated with each diagnostic pathway. As such, discounting of costs and QALYs was not necessary.

#### Costs

The cost of the IDP was based on the catheter laboratory time, guidewire and adenosine required to undertake the procedure in the CorMicA trial [6]. Medication costs were based on medical care provided over the 12 months of the CorMicA trial intervention group, stratified by whether or not the patient was diagnosed with MVA following the IDP. The cost of a repeat coronary angiogram included a package of care surrounding a patient with ANOCA re-presenting in the healthcare system. This includes a standard cardiac catheterisation, two episodes of care in general practice, two cardiology outpatient clinic visits, and two blood, renal, lipid and HbA1c tests. The CorMicA study found that, at baseline, 33% of patients had had at least one coronary angiogram in the previous 12 months. This is taken as an estimate of the proportion of patients with ANOCA likely to re-present in this population following an incorrect diagnosis. Unit costs obtained from the CorMicA study were inflated using the NHS Cost Inflation Index [23] to a common price year of 2025.

#### Health-related quality of life

The CorMicA trial found a QALY gain of 0.104 over 12 months associated with the IDP, compared with standard of care [6]. This QALY gain was interpreted as the benefit of i) a correct diagnosis, ii) appropriate treatment, and iii) increased participation in a cardiac rehabilitation programme. All of these benefits are assumed to apply to a comparable patient population receiving VirtualIMR. However, the QALY gain in CorMicA was based on a diagnosis of both MVA and vasospastic angina (VSA). As VirtualIMR has potential diagnostic value for abnormal microvascular resistance but not coronary artery spasm, the maximum potential QALY gain assumed in this study was re-estimated and revised down to 0.087, which is the QALY gain observed in the CorMicA trial for a population excluding individuals with VSA. At the beginning of the model, patients have a QALY value based on their EQ-5D health utility at baseline in the CorMicA trial, stratified by whether or not the patient had MVA according to the IDP. A patient then derives a QALY gain of 0.087 if they receive a correct diagnosis as a result of either the IDP or VirtualIMR.

#### Economic evaluation framework

Cost-effectiveness was assessed against a willingness-to-pay (WTP) threshold of £35,000 per QALY gained, the upper end of the range used by the National Institute for Health and Care Excellence in technology appraisals [22]. Net monetary benefit (NMB) and incremental NMB (iNMB) were also calculated using this threshold.

#### Sensitivity and headroom analyses

Probabilistic sensitivity analysis (PSA) was undertaken using a 1,000-iteration Monte Carlo simulation, with model parameters represented by probability distributions to characterise parameter uncertainty. Results were illustrated on the cost-effectiveness plane and cost-effectiveness acceptability curves [24]. One-way sensitivity analysis examined the impact of individual parameter uncertainty on cost-effectiveness, varying each parameter by ±20% of its base-case value. Finally, headroom analysis estimated the maximum price at which the IDP and VirtualIMR would remain cost-effective.

## Results

### Patients

Of 151 randomised participants, 78 (51.7%) had microvascular angina, 25 (16.6%) isolated vasospastic angina, 31 (20.5%) both microvascular and vasospastic angina, and 17 (11.3%) non-cardiac chest pain (Fig 2). VirtualIMR was obtained in 145 (96.0%). In six patients, all women, it was not obtained because only a single static frame was archived (n = 4), image calibration was invalid (n = 1) or overlapping vessels prevented accurate tracing (n = 1).

**Fig 2.**
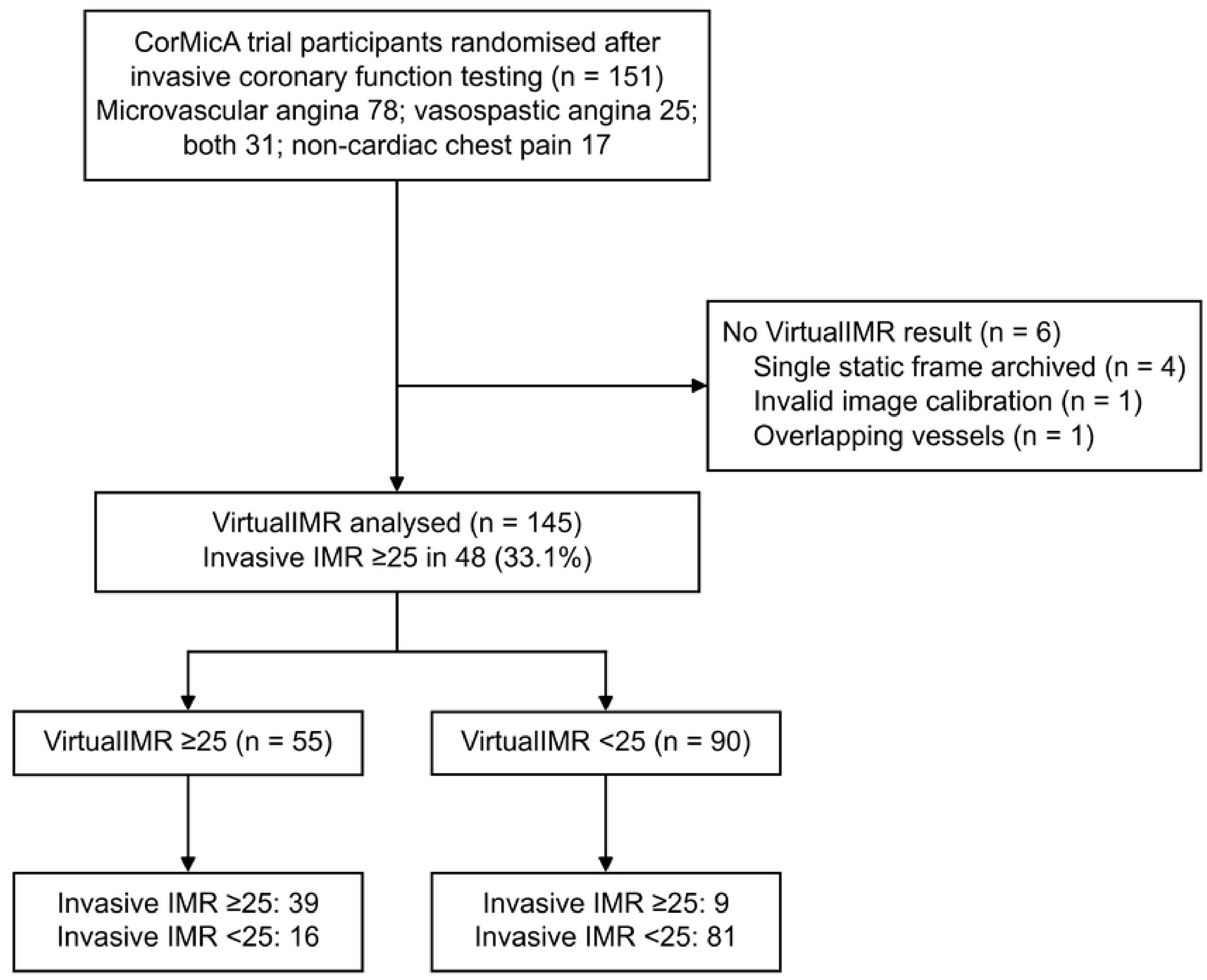
Study flow. Participants in the CorMicA trial who underwent invasive coronary function testing, patients without a VirtualIMR result, and the classification of VirtualIMR against invasive IMR at a threshold of 25 in the 145 analysed patients. IMR, index of microcirculatory resistance; LAD, left anterior descending artery.

The analysed patients had a mean age of 60.7 ± 10.0 years and 105 (72.4%) were women (Table 3). Invasive IMR was ≥25 in 48 (33.1%). Patients with IMR ≥25 were older than those with IMR <25 (63.0 ± 9.1 vs 59.5 ± 10.2 years; P = 0.03), did not differ significantly in sex, and had a higher invasive FFR (median 0.90 vs 0.86; P = 0.002). None of the 24 analysed patients with isolated vasospastic angina had IMR ≥25.

**Table 3.** Characteristics of the analysed patients, overall and by invasive IMR.

| **Characteristic** | **All analysed (n = 145)** | **IMR ≥25 (n = 48)** | **IMR <25 (n = 97)** | **P value** |
|---|---|---|---|---|
| Age, years | 60.7 ± 10.0 | 63.0 ± 9.1 | 59.5 ± 10.2 | 0.03 |
| Women | 105 (72.4) | 32 (66.7) | 73 (75.3) | 0.37 |
| Body mass index, kg/m<sup>2</sup> | 30.3 ± 6.4 | 29.7 ± 5.1 | 30.7 ± 7.0 | 0.58 |
| White ethnicity | 140 (96.6) | 46 (95.8) | 94 (96.9) | 1.00 |
| CorMicA endotype |  |  |  | <0.001 |
| Microvascular angina | 74 (51.0) | 30 (62.5) | 44 (45.4) |  |
| Isolated vasospastic angina | 24 (16.6) | 0 (0.0) | 24 (24.7) |  |
| Microvascular and vasospastic angina | 31 (21.4) | 17 (35.4) | 14 (14.4) |  |
| Non-cardiac chest pain | 16 (11.0) | 1 (2.1) | 15 (15.5) |  |
| Invasive measurement in the LAD | 125 (86.2) | 39 (81.2) | 86 (88.7) | 0.34 |
| Resting aortic pressure, mmHg | 94.0 ± 13.8 | 96.7 ± 14.3 | 92.7 ± 13.4 | 0.08 |
| FFR | 0.88 (0.84–0.92) | 0.90 (0.86–0.93) | 0.86 (0.82–0.91) | 0.002 |
| CFR | 2.55 (1.88–3.52) | 2.30 (1.80–3.20) | 2.70 (1.90–3.70) | 0.18 |
| CFR <2.0 | 44 (30.6) | 16 (34.0) | 28 (28.9) | 0.66 |
| IMR | 20.0 (14.0–28.0) | 32.0 (28.8–42.2) | 15.0 (13.0–20.0) | <0.001 |
| RRR | 3.10 (2.30–4.00) | 2.80 (2.15–3.80) | 3.30 (2.30–4.40) | 0.13 |
| RRR <2.0 | 24 (16.9) | 10 (21.3) | 14 (14.7) | 0.46 |

Values are mean ± standard deviation, median (interquartile range) or n (%). Percentages are of patients with available data; CFR was missing in one patient and RRR in three. One patient classified in the trial as having non-cardiac chest pain had a recorded IMR of 31. P values compare IMR ≥25 with IMR <25 (Mann-Whitney U, chi-square or Fisher’s exact test). CFR, coronary flow reserve; FFR, fractional flow reserve; IMR, index of microcirculatory resistance; LAD, left anterior descending artery; RRR, resistive reserve ratio.

### Diagnostic performance

VirtualIMR was higher in patients with IMR ≥25 than in those with IMR <25 (median 29.0 [26.8–33.4] vs 21.1 [18.4–23.8]; P <0.001). The AUC was 0.81 (95% CI 0.74–0.89; Fig 3). At VirtualIMR ≥25, sensitivity was 81.2% (39/48; 67.4–91.1%), specificity 83.5% (81/97; 74.6–90.3%), positive predictive value 70.9% (39/55; 57.1–82.4%), negative predictive value 90.0% (81/90; 81.9–95.3%) and accuracy 82.8% (120/145; 75.6–88.5%) (Table 4, Fig 4). In the intention-to-diagnose analysis, accuracy was 79.5% (120/151; 72.1–85.6%).

**Fig 3.**
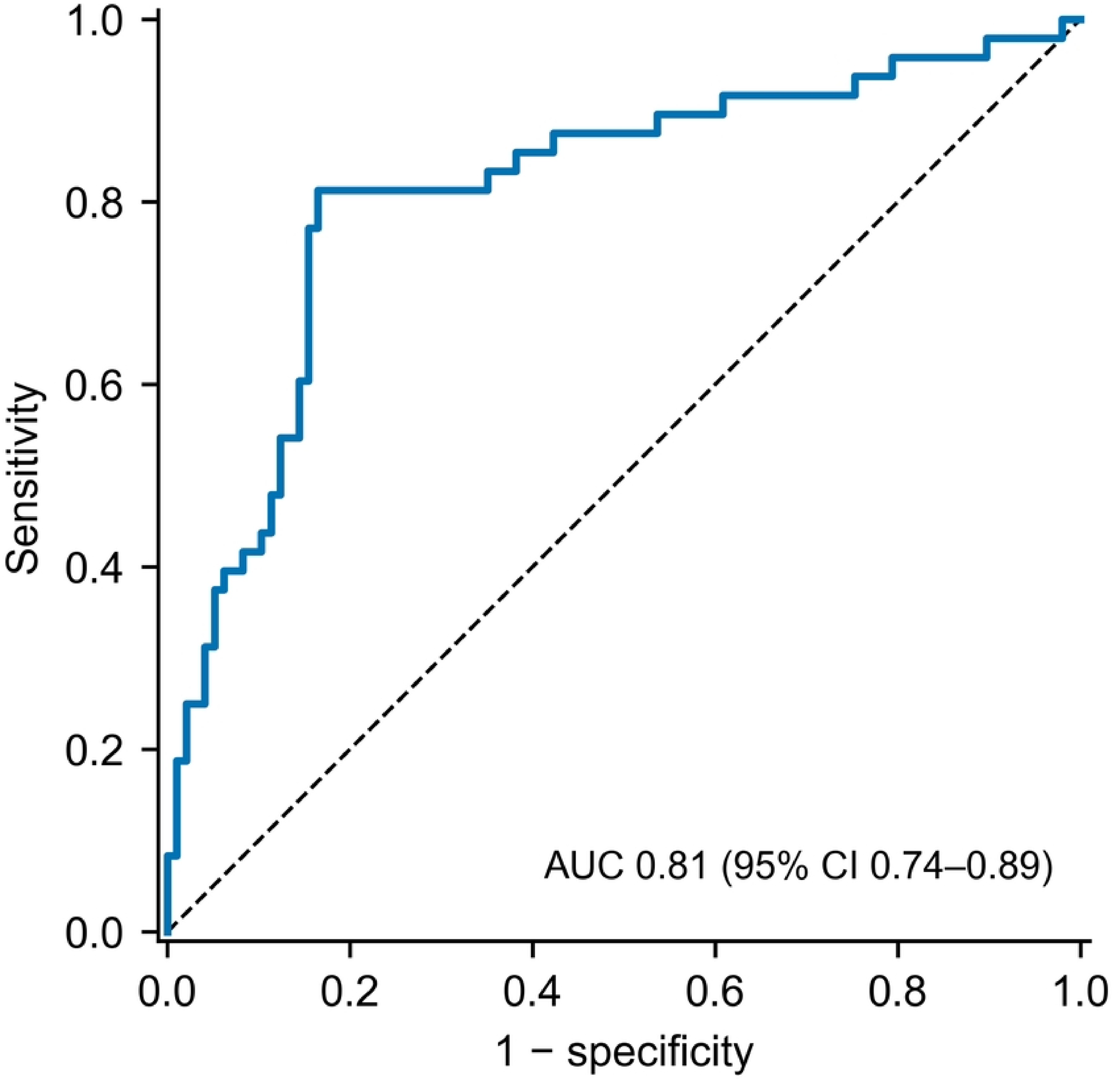
Receiver operating characteristic curve for VirtualIMR in identifying invasive IMR ≥25. n = 145; 48 with IMR ≥25. The dashed line indicates no discrimination. At the prespecified threshold of VirtualIMR ≥25, sensitivity was 81% and specificity 84%. AUC, area under the receiver operating characteristic curve; CI, confidence interval.

**Fig 4.**
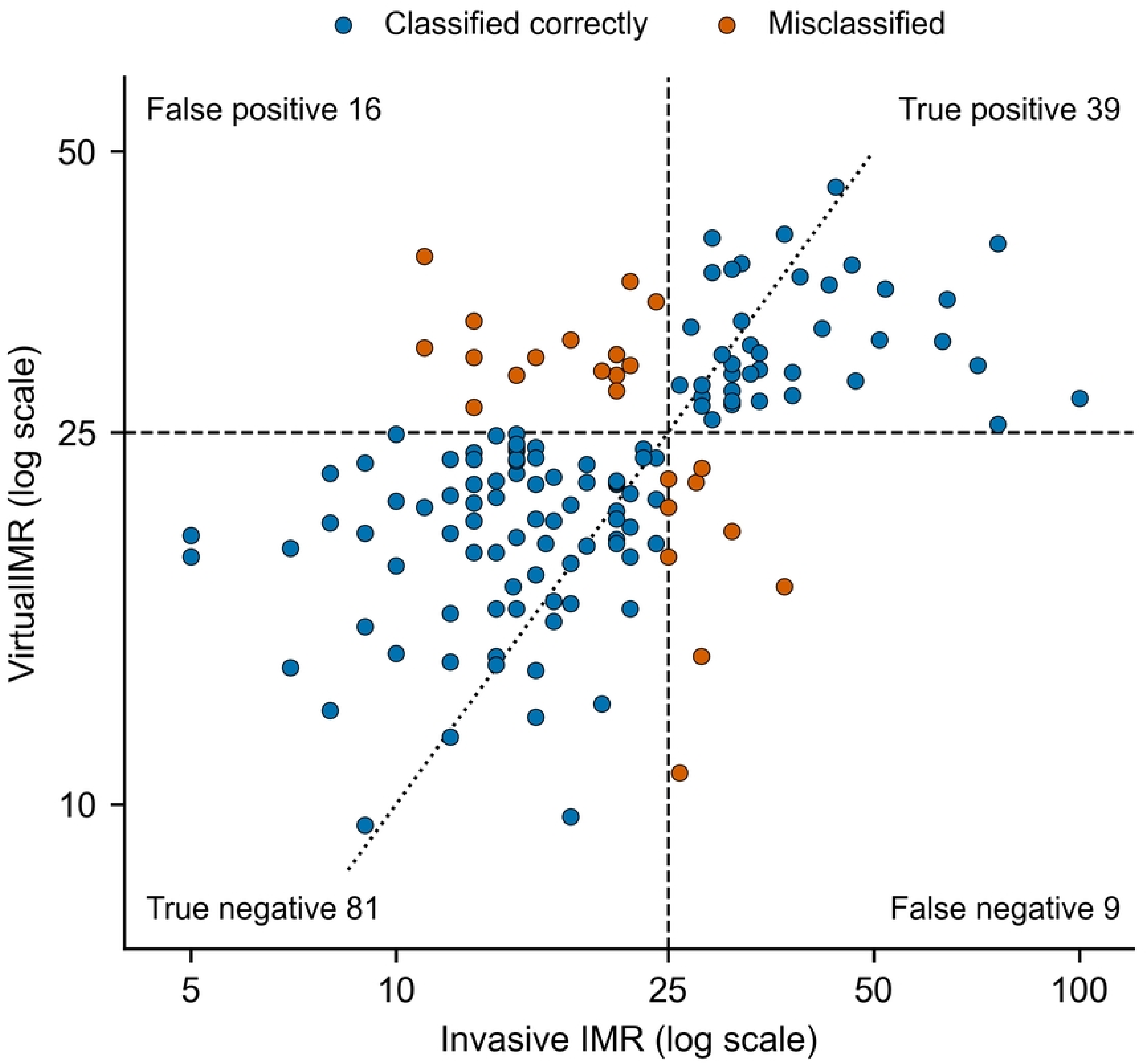
VirtualIMR against invasive IMR in the 145 analysed patients, on logarithmic axes. Dashed lines mark the threshold of 25 for each measure and divide patients into true positive, false positive, false negative and true negative classifications. The dotted line is the line of identity. Blue markers show patients classified correctly and orange markers misclassified patients.

**Table 4.**
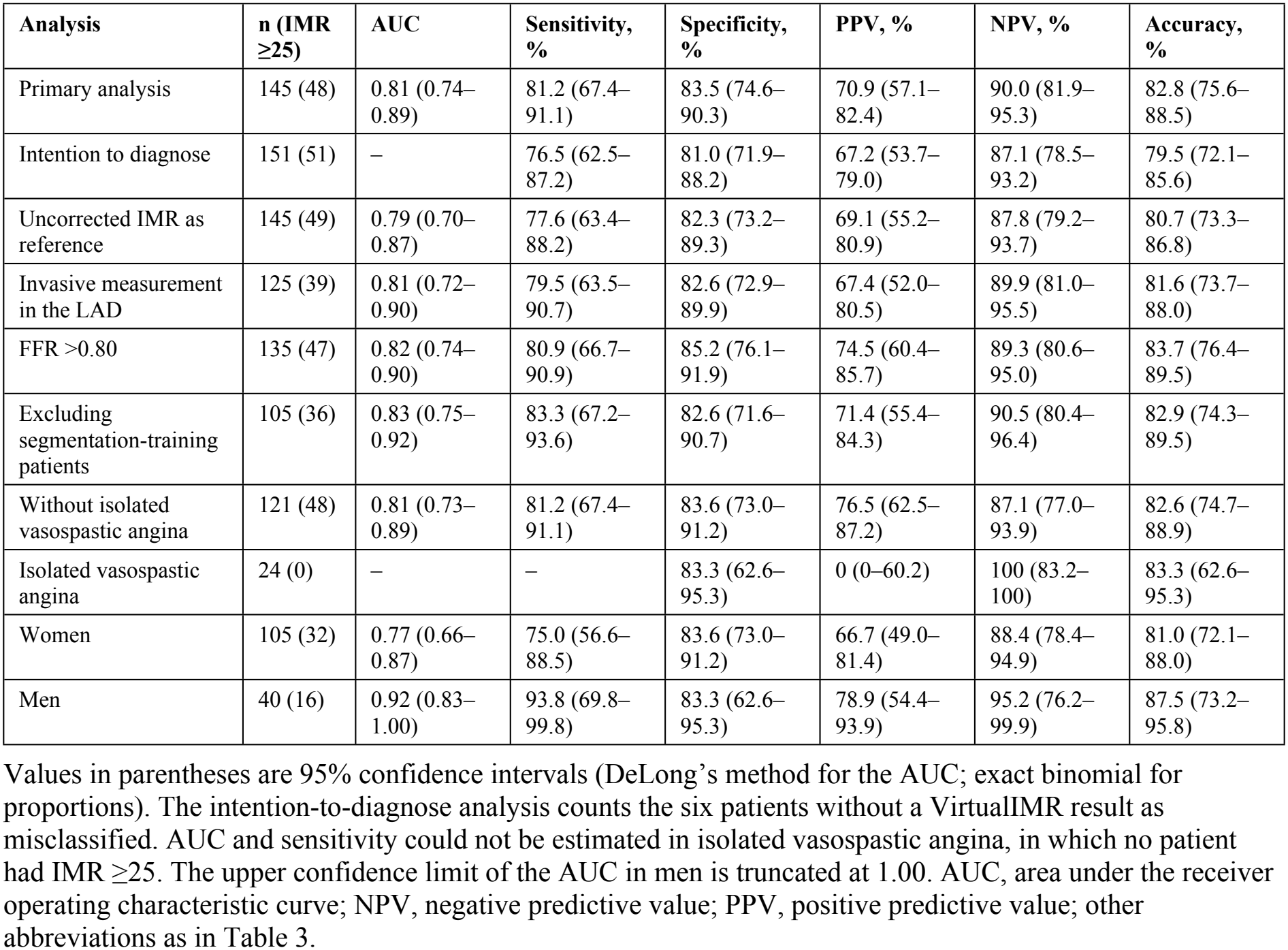
Diagnostic performance of VirtualIMR ≥25 for invasive IMR ≥25.

| **Analysis** | **n (IMR ≥25)** | **AUC** | **Sensitivity, %** | **Specificity, %** | **PPV, %** | **NPV, %** | **Accuracy, %** |
|---|---|---|---|---|---|---|---|
| Primary analysis | 145 (48) | 0.81 (0.74–0.89) | 81.2 (67.4–91.1) | 83.5 (74.6–90.3) | 70.9 (57.1–82.4) | 90.0 (81.9–95.3) | 82.8 (75.6–88.5) |
| Intention to diagnose | 151 (51) | – | 76.5 (62.5–87.2) | 81.0 (71.9–88.2) | 67.2 (53.7–79.0) | 87.1 (78.5–93.2) | 79.5 (72.1–85.6) |
| Uncorrected IMR as reference | 145 (49) | 0.79 (0.70–0.87) | 77.6 (63.4–88.2) | 82.3 (73.2–89.3) | 69.1 (55.2–80.9) | 87.8 (79.2–93.7) | 80.7 (73.3–86.8) |
| Invasive measurement in the LAD | 125 (39) | 0.81 (0.72–0.90) | 79.5 (63.5–90.7) | 82.6 (72.9–89.9) | 67.4 (52.0–80.5) | 89.9 (81.0–95.5) | 81.6 (73.7–88.0) |
| FFR >0.80 | 135 (47) | 0.82 (0.74–0.90) | 80.9 (66.7–90.9) | 85.2 (76.1–91.9) | 74.5 (60.4–85.7) | 89.3 (80.6–95.0) | 83.7 (76.4–89.5) |
| Excluding segmentation-training patients | 105 (36) | 0.83 (0.75–0.92) | 83.3 (67.2–93.6) | 82.6 (71.6–90.7) | 71.4 (55.4–84.3) | 90.5 (80.4–96.4) | 82.9 (74.3–89.5) |
| Without isolated vasospastic angina | 121 (48) | 0.81 (0.73–0.89) | 81.2 (67.4–91.1) | 83.6 (73.0–91.2) | 76.5 (62.5–87.2) | 87.1 (77.0–93.9) | 82.6 (74.7–88.9) |
| Isolated vasospastic angina | 24 (0) | – | – | 83.3 (62.6–95.3) | 0 (0–60.2) | 100 (83.2–100) | 83.3 (62.6–95.3) |
| Women | 105 (32) | 0.77 (0.66–0.87) | 75.0 (56.6–88.5) | 83.6 (73.0–91.2) | 66.7 (49.0–81.4) | 88.4 (78.4–94.9) | 81.0 (72.1–88.0) |
| Men | 40 (16) | 0.92 (0.83–1.00) | 93.8 (69.8–99.8) | 83.3 (62.6–95.3) | 78.9 (54.4–93.9) | 95.2 (76.2–99.9) | 87.5 (73.2–95.8) |

Values in parentheses are 95% confidence intervals (DeLong’s method for the AUC; exact binomial for proportions). The intention-to-diagnose analysis counts the six patients without a VirtualIMR result as misclassified. AUC and sensitivity could not be estimated in isolated vasospastic angina, in which no patient had IMR ≥25. The upper confidence limit of the AUC in men is truncated at 1.00. AUC, area under the receiver operating characteristic curve; NPV, negative predictive value; PPV, positive predictive value; other abbreviations as in Table 3.

### Agreement

VirtualIMR correlated with IMR (Spearman’s rho 0.55, 95% CI 0.41–0.66; P <0.001). The mean difference was 0.8 units, with 95% limits of agreement of −23.9 to 25.5 units (Fig 5). VirtualIMR spanned a narrower range than invasive IMR (9.5 to 45.8 vs 5 to 100), overestimating low values and underestimating high values.

**Fig 5.**
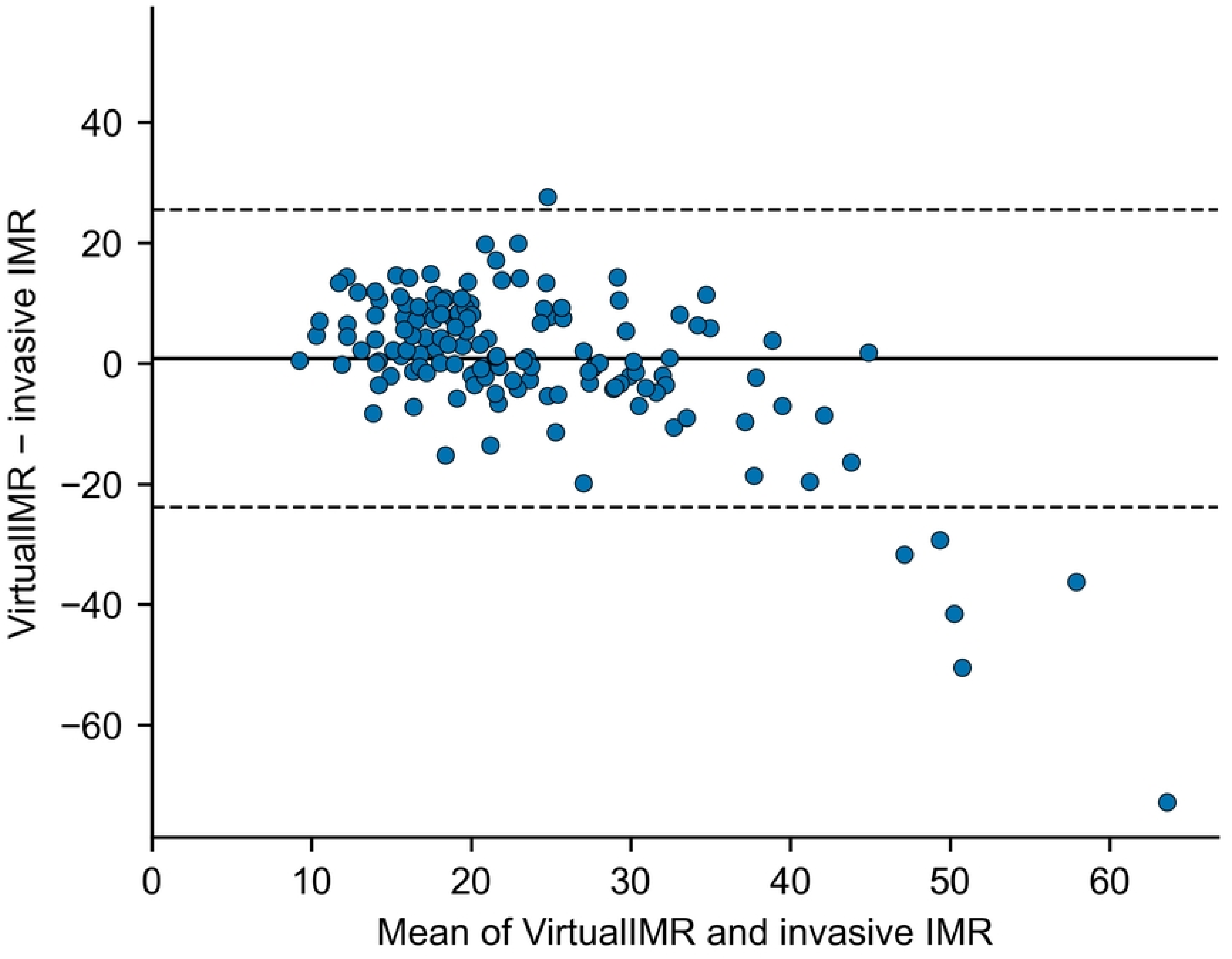
Bland-Altman plot of VirtualIMR against invasive IMR in the 145 analysed patients. The solid line shows the mean difference (0.8 units) and the dashed lines the 95% limits of agreement (−23.9 to 25.5 units).

### Sensitivity and subgroup analyses

Performance was similar with uncorrected IMR as the reference, with invasive measurements in the LAD, with FFR >0.80, and after exclusion of the 40 patients whose angiograms had contributed to the segmentation model (AUC 0.83, 0.75–0.92) (Table 4). In the 121 patients without isolated vasospastic angina, the AUC was 0.81 (0.73–0.89), sensitivity 81.2% and specificity 83.6%. None of the 24 analysed patients with isolated vasospastic angina had IMR ≥25 (median 15.0 [13.0–17.2]), and VirtualIMR was <25 in 20 of them (83.3%; median 20.4 [18.6–23.6]). The AUC was 0.77 (0.66–0.87) in women and 0.92 (0.83–1.00) in men (P = 0.03). In post hoc analyses, women were shorter than men (median height 162 vs 174.5 cm) and had a smaller body surface area (1.85 vs 2.09 m²; both P <0.001). The AUC did not differ between patients below and at or above the median height (0.77 vs 0.82; P = 0.62) or body surface area (0.83 vs 0.80; P = 0.74), or with height or body surface area among women (P = 0.39 and P = 0.11). In logistic regression, the association of VirtualIMR with IMR ≥25 differed by sex (P for interaction = 0.02) but not by height (P = 0.95) or body surface area (P = 0.40), and the interaction with sex remained after adjustment for either (P = 0.005 for both). Wire-measured resting mean transit time, available in 144 patients, correlated with hyperaemic transit time (rho 0.69) and identified IMR ≥25 with an AUC of 0.84 (0.77–0.91), which was similar in women and men (0.83 vs 0.87; P = 0.53). Among patients with IMR ≥25, women had a shorter resting transit time than men (median 1.04 vs 1.41 s; P = 0.03) and a lower IMR (median 31.0 vs 38.5; P = 0.07).

### Cost-effectiveness

The expected total cost and QALYs per person were £552 and 0.624 QALYs for no testing; £691 and 0.711 QALYs for the IDP; and £287 and 0.696 QALYs for VirtualIMR (Table 5).

**Table 5.**
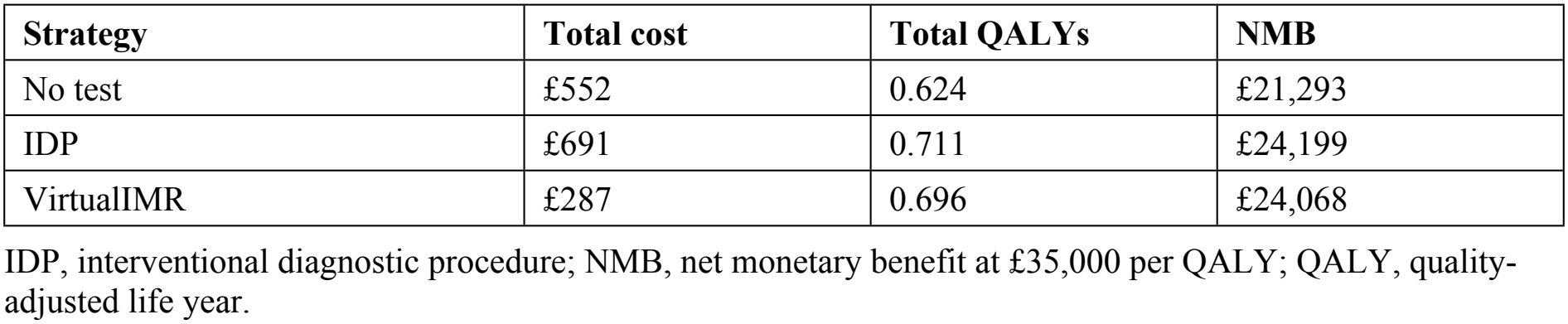
Base-case results for each diagnostic strategy: mean total costs, QALYs and NMB.

| **Strategy** | **Total cost** | **Total QALYs** | **NMB** |
|---|---|---|---|
| No test | £552 | 0.624 | £21,293 |
| IDP | £691 | 0.711 | £24,199 |
| VirtualIMR | £287 | 0.696 | £24,068 |

IDP, interventional diagnostic procedure; NMB, net monetary benefit at £35,000 per QALY; QALY, quality-adjusted life year.

The IDP was associated with additional costs and QALYs, compared with no test: £139 and 0.087 QALYs. VirtualIMR was associated with lower costs and additional QALYs, compared with no test: −£265 and 0.072 QALYs. VirtualIMR therefore dominates no test. VirtualIMR was associated with lower costs and fewer QALYs, compared with the IDP: −£403 and −0.015 QALYs (Table 6).

**Table 6.**
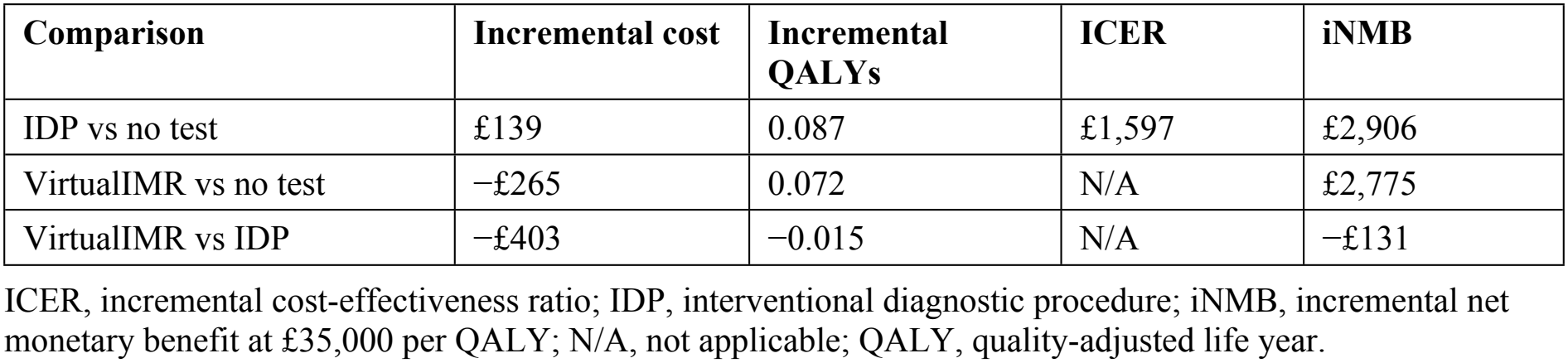
Base-case results for each comparison: incremental costs, QALYs and NMB.

| **Comparison** | **Incremental cost** | **Incremental QALYs** | **ICER** | **iNMB** |
|---|---|---|---|---|
| IDP vs no test | £139 | 0.087 | £1,597 | £2,906 |
| VirtualIMR vs no test | −£265 | 0.072 | N/A | £2,775 |
| VirtualIMR vs IDP | −£403 | −0.015 | N/A | −£131 |

ICER, incremental cost-effectiveness ratio; IDP, interventional diagnostic procedure; iNMB, incremental net monetary benefit at £35,000 per QALY; N/A, not applicable; QALY, quality-adjusted life year.

The uncertainty surrounding mean cost and QALY gain for each strategy over 1,000 iterations of a Monte Carlo simulation is illustrated on the cost-effectiveness plane in Fig 6. The majority of incremental costs and QALYs for VirtualIMR, compared with no test, lie in the south-east quadrant of the plane, implying that VirtualIMR is less costly and more effective. The majority of incremental costs and QALYs for VirtualIMR, compared with the IDP, lie in the south-west quadrant of the plane, implying that VirtualIMR is less costly and less effective.

**Fig 6.**
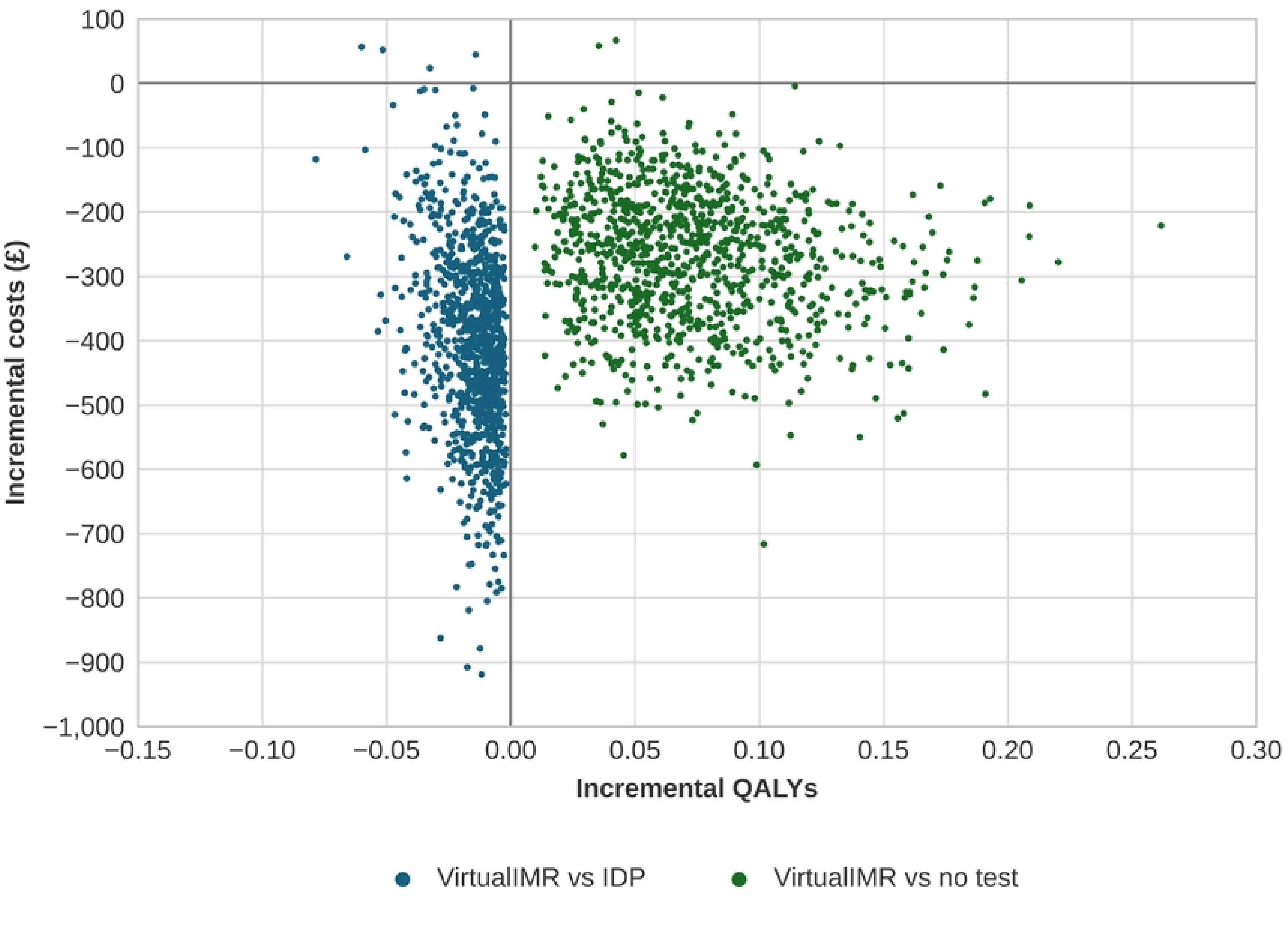
Cost-effectiveness plane. Incremental costs and QALYs for VirtualIMR compared with the IDP and with no test, from 1,000 iterations of the probabilistic sensitivity analysis. IDP, interventional diagnostic procedure; QALY, quality-adjusted life year.

The probability of cost-effectiveness was estimated using the cost-effectiveness acceptability curve (CEAC) (Fig 7). At a WTP threshold of £35,000 per QALY, the probability of VirtualIMR being cost-effective was 46%, the IDP 54% and no test 0%.

**Fig 7.**
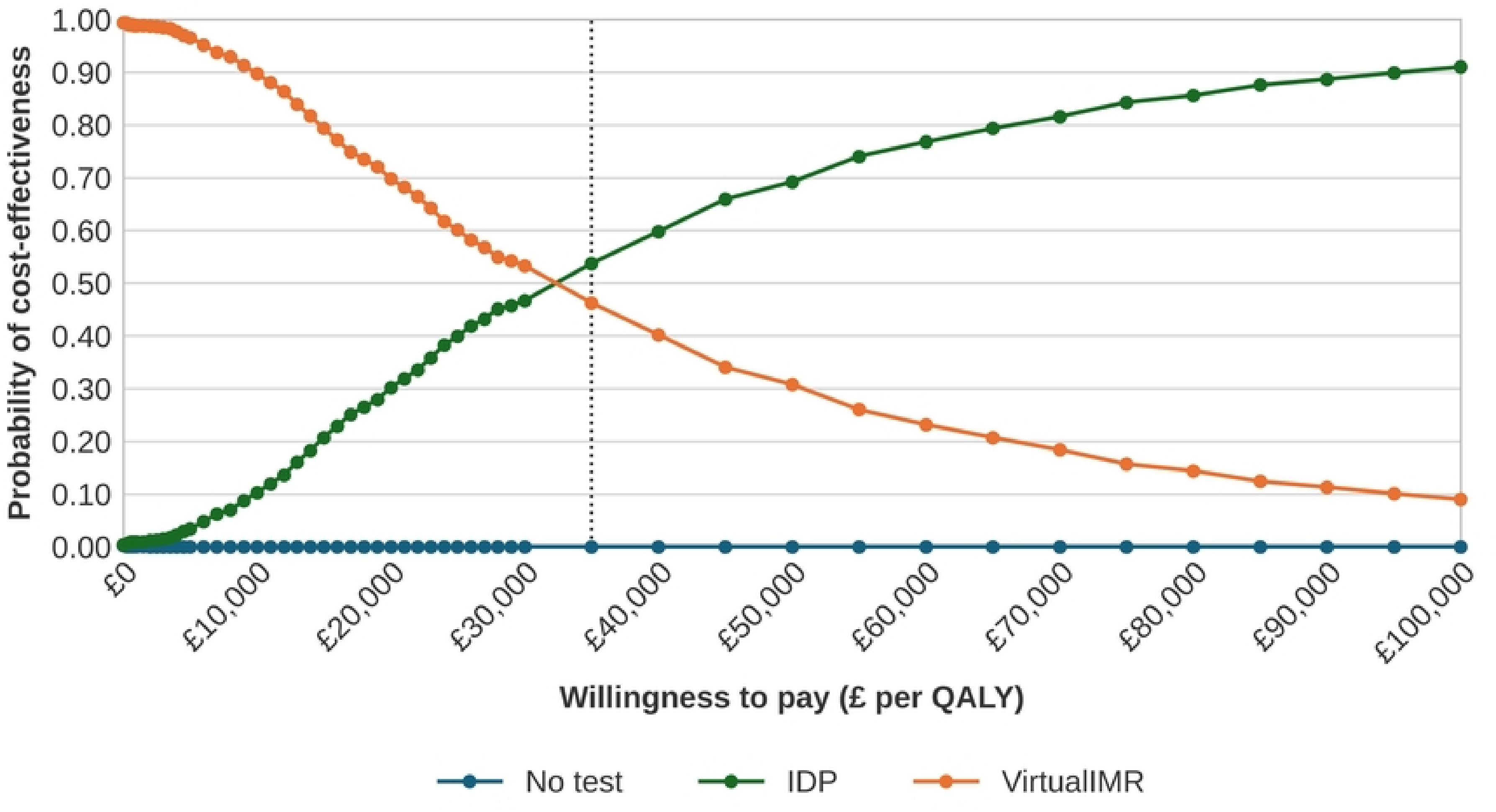
Cost-effectiveness acceptability curves. Probability that each strategy is cost-effective across willingness-to-pay thresholds. The vertical dotted line marks £35,000 per QALY. IDP, interventional diagnostic procedure.

One-way sensitivity analysis found that the MVA treatment effect on QALYs had the biggest impact on cost-effectiveness (expressed as iNMB) in the VirtualIMR vs no test comparison (Fig 8). The sensitivity and specificity of VirtualIMR had the second and third largest impact, respectively.

**Fig 8.**
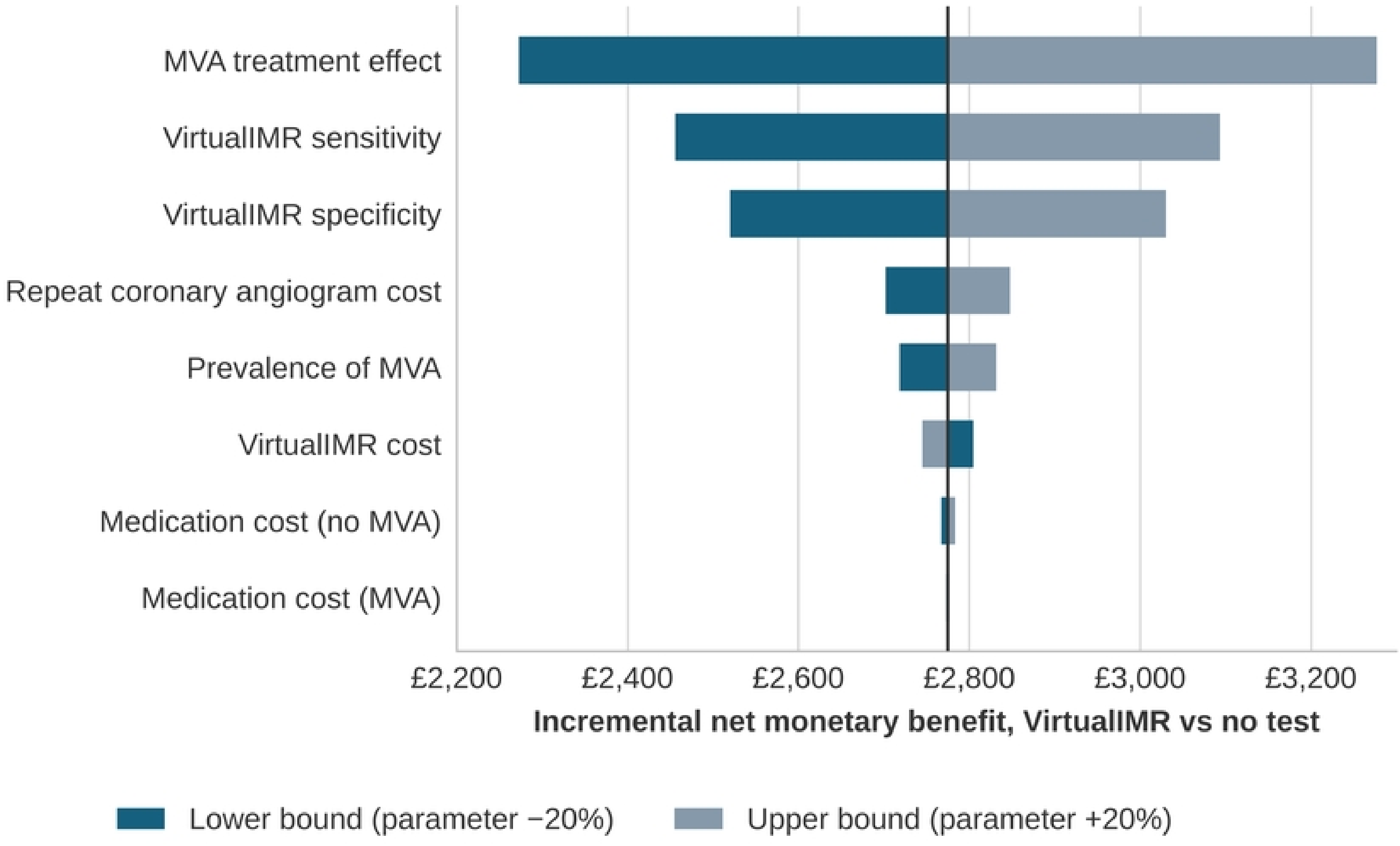
One-way sensitivity analysis of VirtualIMR compared with no test. Incremental net monetary benefit at £35,000 per QALY when each parameter is varied by ±20% of its base-case value. The vertical line marks the base case. MVA, microvascular angina.

### Headroom analysis

We found that the maximum price at which VirtualIMR was likely to be considered cost-effective, compared with no test, was £2,925 per test. This is due to the reduced cost and increased QALYs associated with VirtualIMR.

## Discussion

In all randomised CorMicA participants, VirtualIMR, an index derived from routine resting angiograms and catheter pressure, identified invasive IMR ≥25 with an AUC of 0.81, a sensitivity of 81% and a specificity of 84%. A comparison of three hypothetical diagnostic strategies in patients with ANOCA without isolated vasospastic angina found that both VirtualIMR and the IDP were likely to be cost-effective, compared with no test. VirtualIMR was less costly (£403) and less effective (0.015 QALYs) than the IDP.

### Comparison with other angiography-derived indices

Earlier angiography-derived estimates of IMR, mostly assessed in small studies and often in acute coronary syndromes, reported pooled sensitivity and specificity of 82% and 83% [10,11]. A blinded core laboratory comparison of five methods from three software platforms in 270 patients found AUCs of 0.53 to 0.58 against wire-based IMR [12]. These methods typically derive hyperaemic flow from contrast frame counts, either under assumed hyperaemic conditions or from hyperaemic acquisitions [10,12]. VirtualIMR instead objectively derives contrast transit through image processing from resting acquisitions with a physiological model trained against paired invasive measurements to predict hyperaemic microvascular resistance. Populations and the prevalence of abnormal IMR differ between studies (29.6% of vessels in the core laboratory study [12] and 33.1% of patients here), and independent, blinded evaluation alongside other methods in a common cohort is the next step.

IMR is by definition a hyperaemic index, and VirtualIMR should be understood as an estimate of hyperaemic microvascular resistance made without inducing hyperaemia. The underlying principle is that resting contrast transit carries information about hyperaemic resistance: in this cohort, resting transit time measured with the guidewire correlated with hyperaemic transit time and, on its own, identified IMR ≥25 with an AUC of 0.84. VirtualIMR therefore depends on the relationship between resting and hyperaemic flow learned in the training cohorts, and patients whose vasodilator response departs from that relationship will be misestimated. This is consistent with the modest agreement and compressed range of values that we observed.

### Clinical implications

Agreement in individual patients was modest, with wide limits of agreement and a compressed range of values, so VirtualIMR is best interpreted as a classification of microvascular resistance rather than a substitute on the same scale for the invasive IMR value. At the prevalence in this cohort, a positive result raised the probability of IMR ≥25 to 71% and a negative result lowered it to 10%. Because VirtualIMR is derived from a standard coronary angiogram, without additional acquisitions, equipment, drugs or procedure time, it could extend microvascular assessment to routine coronary angiography. A VirtualIMR <25 was correct in 90% of patients (negative predictive value 90.0%), so VirtualIMR may be useful as a rule-out test for abnormal microvascular resistance. This could inform clinical decisions in patients whose CFR is already known from non-invasive testing. The approach may be useful in centres with or without invasive coronary function testing, and particularly in those that do not offer it.

VirtualIMR addresses one component of the CorMicA endotypes. Microvascular angina was also diagnosed by abnormal CFR, resistive reserve ratio or microvascular spasm [1,16], and 58 of the 105 analysed patients with microvascular or mixed angina had IMR <25. VirtualIMR was <25 in 20 of the 24 patients with isolated vasospastic angina, none of whom had IMR ≥25, so a normal result does not exclude vasospasm. CFR may be estimated using non-invasive diagnostic methods that are available within routine clinical care. VirtualIMR therefore complements rather than replaces CFR measurement and acetylcholine testing.

Currently, intracoronary administration of acetylcholine is off-label and is not available in most cardiac centres worldwide. Accordingly, a common approach is for cardiologists to refer patients with refractory ANOCA for intracoronary acetylcholine testing in a specialist centre. This approach aligns with the 2024 European Society of Cardiology guidelines, which recommend invasive coronary function testing for patients with persistent symptoms and impaired quality of life (class I, level of evidence B), whereas intracoronary acetylcholine testing during angiography to assess microvascular spasm has a class IIb recommendation (may be considered) [7]. Using VirtualIMR at the index angiogram, and referring patients for acetylcholine testing if symptoms persist, would be consistent with these recommendations.

Discrimination appeared lower in women than in men. Coronary artery calibre varies with body size, but the difference was not explained by height or body surface area. Women have higher resting coronary flow than men with similar hyperaemic resistance [25], and here women with IMR ≥25 had a shorter resting transit time, and tended to have a lower IMR, than men, so their abnormal values lay closer to the threshold. However, wire-measured resting transit time identified IMR ≥25 equally well in women and men, so resting physiology does not fully account for the difference, and with only 40 men the estimate in men is imprecise. This post hoc finding requires prospective testing.

### Economic implications

In this model the IDP remained cost-effective compared with no test (£1,597 per QALY gained), in keeping with the trial-based analysis (£4,500 per QALY gained) [6]. VirtualIMR cost less than either alternative, and at £35,000 per QALY the choice between VirtualIMR and the IDP was finely balanced (46% and 54% probability of being cost-effective).

The CorMicA clinical trial and health economic analysis were published in 2018 and 2021, respectively. Since then, uptake of the IDP has been limited [8]. Reasons for this include the need for a dedicated guidewire, a hyperaemic agent, additional procedure time and trained staff. A key value proposition of VirtualIMR is that it enables the investigation of microvascular resistance from the angiogram that has already been acquired, without an additional wire, drug or procedure time, reducing scarce NHS time, resource use and patient risk. This means that VirtualIMR could be implemented in routine NHS care at low cost. VirtualIMR may also act as a wire-free “gatekeeper” to the IDP, with patients who have a negative VirtualIMR and persistent symptoms proceeding to the IDP for CFR measurement and acetylcholine testing.

### Limitations

This was a retrospective analysis, and with 48 patients with IMR ≥25 the confidence intervals are wide. The reference standard was IMR in a single vessel, which was not the LAD in 20 patients. VirtualIMR does not detect coronary artery spasm, and the economic model was restricted to patients without isolated vasospastic angina. VirtualIMR was not obtained in six patients (4.0%) for the reasons given in the Results, and inter-operator reproducibility was not assessed. The analyses by sex and body size were post hoc and exploratory. The economic evaluation relied on estimates of prevalence, costs and quality of life from the CorMicA study. It is assumed that these estimates are applicable to the VirtualIMR population and that the impact of the VirtualIMR test results would be comparable to those obtained via the IDP. In CorMicA, MVA was also diagnosed from a reduced CFR or microvascular spasm during acetylcholine testing (without epicardial spasm). CFR cannot be estimated from resting acquisitions, so patients diagnosed on these criteria alone would not be identified by VirtualIMR, and the model, which took its accuracy from the comparison with invasive IMR, does not account for them. The model also had a one-year time horizon, treated the IDP as a perfect reference standard and used an assumed price for VirtualIMR. A future study should focus on prospectively comparing VirtualIMR directly against the IDP and collecting resource use and patient-reported outcomes.

## Conclusions

In patients with ANOCA, VirtualIMR identified abnormal microvascular resistance from routine resting angiograms and catheter pressure with an AUC of 0.81. In an exploratory economic model, VirtualIMR was likely to be cost-effective compared with no test, and less costly and less effective than the IDP. Prospective multicentre validation is warranted.

## Data Availability

The data underlying this study are participant-level clinical data and coronary angiograms from the CorMicA trial. They cannot be shared publicly because they contain potentially identifying patient information and the participants did not consent to public release of their data. The summary data supporting the findings are within the manuscript. Requests from qualified researchers for access to de-identified data can be sent to the University of Glasgow Research Data Management service and will be considered subject to approval by the trial sponsor and a data sharing agreement. The VirtualIMR software is proprietary and is not publicly available.

## Acknowledgments

We thank the participants and investigators of the CorMicA trial.

## Supporting information

S1 Checklist. STARD 2015 checklist.

S2 Checklist. CHEERS 2022 checklist.

